# The experiences of sexual health promotion and the barriers and facilitators in following sexual health recommendations amongst LGBTQ+ inclusion health groups

**DOI:** 10.64898/2026.12.06.26369765

**Authors:** Dani Plowman, Chantal Edge, Hamish Mohammed, Lucy Wainwright

## Abstract

**Background:** Inequalities in sexual health are well established amongst LGBTQ+ (Lesbian, Gay, Bisexual, Transgender, Queer and other sexual and gender identity minorities) groups, and some inclusion health groups. This research aimed to investigate the experiences of LGBTQ+ inclusion health groups receiving or seeking out sexual health related support and the barriers and facilitators in following sexual health recommendations.

**Methods:** This qualitative study was informed by intersectionality theory and behavioural insights theory, particularly the Capability, Opportunity, Motivation-Behaviour (COM-B) model. Semi-structured interviews were conducted with 34 participants based in London and the Southeast of England. Eligible participants self-identified as LGBTQ+ and as having experience of one or more specified inclusion health groups (involvement with the criminal justice system, experience of homelessness, involvement in sex-work, experience of substance use issues). Following data collection, thematic analysis was undertaken.

**Results:** Experiences of stigma and access issues arose as key themes to seeking out sexual health services and support. Barriers included issues in the attitude, knowledge and LGBTQ+ awareness of professionals. Risk perception, substance use and the lack of LGBTQ+ tailored sexual health promotion were noted as barriers to following safer sex advice. Participants outlined the need for more accessible and inclusive services.

**Conclusions:** Further work is required to develop sexual health interventions that are accessible and inclusive of LGBTQ+ inclusion health groups. Ensuring sexual health promotion and support are inclusive for these groups is key to providing equitable care, reducing health inequalities and meeting national ambitions including HIV elimination.

## Introduction

Although routine monitoring data is sparse, evidence suggests that Lesbian, Gay, Bisexual, Transgender, Queer and other sexual/gender identity minority (LGBTQ+) people may be over-represented in some inclusion health groups [1], [2], [3], [4]. Although, there also appear to be differences in representation levels between specific groups of sexual identity minorities and gender identity minorities. Stigma, both ‘felt’ and ‘enacted’, is common amongst LGBTQ+ and inclusion health groups. Having dual identities has the potential to further marginalise these groups and may impact on health and wellbeing as well as access to services [4].

A recent review of reviews outlined higher rates of sexually transmitted infections, HIV and Hepatitis C amongst some inclusion health groups and some LGBTQ+ groups [5]. Although the research literature is more limited amongst sexual minority women, UK Health Security Agency’s (UKHSA) annual data relating to new STI diagnoses indicated that women who have sex with women had higher rates of chlamydia, gonorrhoea and herpes diagnoses compared to women who have sex with men and men who have sex with women [6]. Although, it should be noted that the absolute numbers amongst women who have sex with women were small.

Ensuring sexual health promotion and support are inclusive for these groups is key to providing equitable care, reducing health inequalities and meeting national ambitions, for instance around HIV elimination [7]. This explorative research aimed to investigate the experiences of LGBTQ+ inclusion health groups who are receiving or seeking out sexual health related promotion or advice and what the barriers and facilitators are in following sexual health recommendations.

## Materials and methods

### Theoretical frameworks

Two key theoretical frameworks were drawn upon for this study. Intersectionality theory was utilised to support the design of the study and the analysis process [8]. Secondly, behavioural insights theory was drawn upon, with particular reference to the Capability, Opportunity, and Motivation Model of Behaviour (COM-B model) [9]. This framework was utilised in the development of the interview schedule, particularly with regards to exploring barriers and facilitators of seeking out and following sexual health recommendations and was also used to support the deductive process to identify themes in the data.

### Study participants

The opportunity to be involved in the research was promoted through posters, social media posts and key workers at a range of organisations based in London or the Southeast of England that support inclusion health groups and/or LGBTQ+ groups. Individuals who were interested in taking part contacted the research team directly via phone or email to discuss the research and confirm eligibility.

Eligible participants:

- Spoke English;
- Were aged over 18;
- Were able to give informed consent to participate in the study;
- Self-identified as LGBTQ+;
- Have experience of one or more inclusion health groups (involvement with the criminal justice system, experience of homelessness, involvement in street or premises based sex-work, experience of substance misuse.)

The sample was therefore self-selecting. The research sought to undertake an intersectional approach, and therefore a diverse sample was sought. The demographics of participants was assessed on an ongoing basis. Recruitment of white, cis, gay men was paused during the process, as the sample was disproportionately comprised of this group. Additional efforts were then made by the research team to reach groups that were under-represented in the research, including cis women, younger people, and racially minoritised people (people from Black, Asian or other ethnic groups that are marginalised due to systemic oppression).

### Data collection

The research project was sponsored and led by UKHSA. However, EP:IC, an organisation with experience of engagement in inclusion health settings, was commissioned to undertake the recruitment and interviewing process.

In total, 34 individual, semi-structured interviews were undertaken with eligible participants. The interview schedule was developed iteratively in consultation with a multi-agency research steering group and people with lived experience. It was not pilot tested.

Interviews took place between February and July 2023 between one interviewer and one participant. Only one interview was conducted per participant. These were held either in person, for instance within an inclusion health setting, or via MS Teams, depending on the needs of the individual. Interviews lasted for approximately one hour.

Interviews were transcribed either via MS teams or through listening back to audio recordings of the interviews. Any identifiable details within each transcript were redacted.

A hybrid approach to interviews was undertaken with peer researchers and the director of research at EP:IC (of mixed genders) undertaking these, due to the timeframes required for the project. Nine interviewers were trained, had experience in engaging with participants on sensitive topics and received a comprehensive briefing on the research project.

### Analysis

Analysis was undertaken by one researcher (DP). Anonymised data was uploaded to NVivo 14 to enable thematic analysis. Patterns were identified through a rigorous process of data familiarisation, data coding, and theme development and revision. A combination of inductive and deductive methods to identify themes in the data were utilised, with the deductive element referencing the COM-B theoretical framework.

During this process, early themes were presented to the multi-agency steering group which included people with lived experience. Following this, analysis continued along with demographic analysis, aligned to our intersectionality informed approach.

### Ethics

The research team complied with all relevant data protection legislation, as well as the project sponsor UKHSA’s internal data protection requirements, including the completion of a Data Privacy Impact Assessment.

The IRAS protocol for this study is 322819. NHS ethics approval was received via York Research Ethics Committee on 24^th^ January 2023. HMPPS ethics approval was received on 17^th^ April 2023.

## Results

### Demographics

Participant characteristics are outlined in table one. There was significant overlap in participants’ experience of inclusion health groups, with 79% of participants reporting experience of more than one of the four inclusion health groups. A high proportion of participants had experience of substance misuse or homelessness (79%). 41% of participants had experience of premises or street-based sex work and 32% had experience of the criminal justice system.

The sample was slightly skewed towards cis men, although over a third of the sample identified as trans or gender diverse (TGD). 29% of the sample identified as gay men, 24% identified as bisexual and 15% identified as gay women/lesbians. A high proportion (71%) of participants reported at least one disability. Almost one in four (38%) of participants were from White Other backgrounds, with slightly fewer from White British backgrounds. The remaining participants (27%) were from racially minoritised backgrounds.

Regarding age, the majority of the sample were between 30 and 50 years old. Just over one quarter (26%) of the sample reported that English was not their main language, although all participants spoke English well, as per the eligibility criteria. The majority of people lived in a large city (79%).

**Table 1.** Characteristics of research participants.

| **Characteristics** | **Number** | **Percentage** |
|---|---|---|
| **Inclusion health group** |  |  |
| Substance misuse | 27 | 79% |
| Homelessness | 27 | 79% |
| Sex work | 14 | 41% |
| Criminal justice system | 11 | 32% |
| **Gender identity** |  |  |
| Cisgender man | 16 | 47% |
| Cisgender woman | 6 | 18% |
| Trans or gender diverse | 12 | 35% |
| **Sexual orientation** |  |  |
| Gay man | 10 | 29% |
| Bisexual | 8 | 24% |
| Gay woman/lesbian | 5 | 15% |
| Other or multiple SOs | 5 | 15% |
| Queer | 3 | 9% |
| Heterosexual or straight | 3 | 9% |
| **Disability** |  |  |
| Yes | 24 | 71% |
| No | 9 | 26% |
| Unanswered | 1 | 3% |
| **Ethnicity** |  |  |
| Asian and Asian British | 3 | 9% |
| Black and Black British | 3 | 9% |
| Mixed or multiple ethnicities | 3 | 9% |
| White British | 12 | 35% |
| White Other | 13 | 38% |
| **Age group** |  |  |
| 20-29 years | 2 | 6% |
| 30-39 years | 13 | 38% |
| 40-49 years | 12 | 35% |
| 50-59 years | 5 | 15% |
| 60-69 years | 2 | 6% |
| **Main language** |  |  |
| English | 24 | 71% |
| Other | 9 | 26% |
| Unknown | 1 | 3% |
| **Type of community** |  |  |
| Large city | 27 | 79% |
| Small city of town | 3 | 9% |
| Other (including secure estate) | 4 | 12% |

This research has outlined a wide range of experiences, barriers and enablers of accessing sexual health support and in following sexual health recommendations for LGBTQ+ inclusion health groups. Key themes across four main domains are presented below.

### Barriers and facilitators to seeking sexual health support

The key themes arising in relation to barriers and facilitators of seeking out sexual health support are noted in table two with exemplar participant quotations.

**Table 2.**
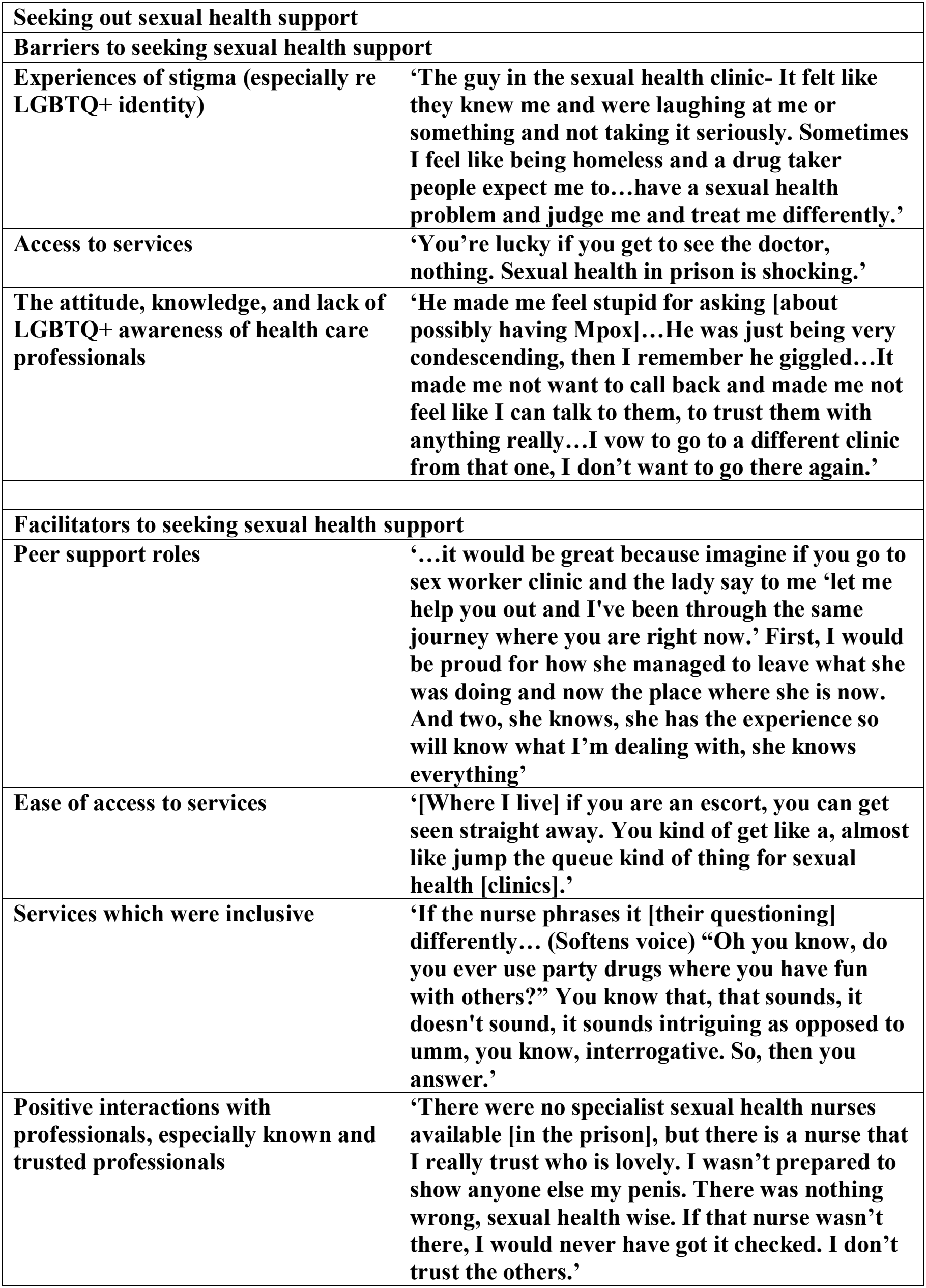
Key themes arising in relation to barriers and facilitators of seeking out sexual health.

The most dominant theme arising with regards to accessing sexual health support was stigma. Most commonly, the stigma participants referred to was in relation to their LGBTQ+ identity, rather than their experience of being part of an inclusion health group. Although some participants noted the compounding effect on shame of both LGBTQ+ identity and inclusion health group status. Participants noted the impact of both felt and enacted stigma [10], which affected their accessing of sexual health support. Gay and bi cis men reported this as a prominent experience, as did TGD participants. Expectations of judgement from services were particularly high for participants involved in sex work.

Another key theme in relation to barriers to seeking sexual health support were access issues. Participants noted difficulties obtaining an appointment, especially for those who were neurodiverse. Some participants highlighted that obtaining sexual health support was easier prior to COVID-19, when there were more walk-in clinics available. Although sexual health services do not require an NHS number or proof of right to remain to access, immigration status was a perceived barrier for some participants. The experience of homelessness was also highlighted by some as a barrier. Participants with experience of the criminal justice system particularly emphasised poor access to sexual health support, due to health resource in prison but also due to worries about the consequences of seeking sexual health support.

A further theme related to the negative attitudes, lack of knowledge to meet the presenting need, and limited LGBTQ+ awareness amongst some health care professionals. Such experiences or concerns were more prevalent in non-specialist settings, such as in GP practices when seeking sexual health advice, compared to sexual health clinics. TGD participants reported these experiences more commonly than cis participants.

The most prominent theme arising in relation to facilitators for seeking out sexual health support was that of peer support roles within services. Participants felt such roles were facilitators of accessing sexual health services in several ways. Firstly, it addresses a power balance inherent in the professional and patient relationship. Additionally, it was outlined that peer support roles can help put patients at ease and enables trust to be established more quickly. A further benefit was that peer support workers were likely to have a good understanding of their needs.

Further to this, ease of access to services emerged as a key theme. This largely related to the use of technology such as through remote STI testing processes, receiving STI testing results (if negative) via text message, and online appointments. Participants with a physical disability or mobility issue highlighted the use of technology as an enabler to accessing services or testing. Additionally, some participants outlined that some services had a prioritisation process in place for more at risk groups, such as those taking part in chemsex and those involved in sex work, which was helpful for facilitating easy access.

Inclusive services were seen as facilitators for accessing sexual health support. This included the use of appropriate language (for instance, not assuming a person’s sexual identity), LGBTQ+ signifiers in clinic spaces, staff knowledge and non-judgement of behaviours, such as chemsex, and the representation of LGBTQ+ people within services. This theme arose more commonly amongst TGD groups compared to cis groups, and bi/queer people compared to gay men or women.

The final theme of note was the importance of positive interactions with healthcare professionals, particularly known and trusted professionals in seeking out sexual health support. These professionals were often described as approachable, supportive and taking the time to ensure patients understood any sexual health advice. Some participants noted that having a known and trusted healthcare professional could be the difference between accessing services or testing, or not.

### Barriers and facilitators to following sexual health advice

The key themes arising in relation to barriers and facilitators of following sexual health advice are noted in table three.

**Table 3.** Key themes arising in relation to the barriers and facilitators of following sexual health advice.

| **Following sexual health advice** |  |
|---|---|
| **Barriers to following sexual health advice** |  |
| **Experiences of stigma (especially re LGBTQ+ identity)** | **‘I still have those thoughts from the 80s and 90s from the Daily Mail or the Sun that being gay, LGBTQ+, is wrong… so numbing those out through substance use is one thing and then engaging in the risky sexual behaviour to seek validation…’** |
| **The perception of risk** | **‘There's PEP and there's PrEP, there's people that are on meds and then are [untransmittable]. So, you know, big scary AIDS isn't big and scary…Chlamydia, gonorrhoea, syphilis, those things are just an inconvenience.’** |
| **A lack of preventative sexual health information** | **‘I don't think I'm even asked if I'm sexually active anymore, I don't know if it's my age or what but no it doesn't… I can't recall it coming up.’** |
| **Facilitators of following sexual health advice** |  |
| **Access to appropriate information** | **‘Encouraging using like dental dams and things because it's not, it’s not mainstream, it's not talked about a lot.’** |
| **Delivery of information** | **‘So NHS has their channel that they put some things, problem is they do very short videos, like two minutes where they try to be very professional. If people were looking on YouTube they don’t want someone professional- they want someone who sits there and tells it like we are talking, so you can feel relatable. [In the context of PrEP] I’m looking for what was the experience of someone taking it…’** |
| **Perception of importance of health** | **‘I always say to her [a friend] and to anyone that I know personally, it’s important to look after ourselves because we don't have family in [the UK] You have to look after yourself because when you are ill, you have to rely on yourself.’** |
| **Access to preventative measures** | **‘There used to be a van that would go down there [cruising site] and offer people tea or coffee all night, a place to stay if someone had maybe taken too many drugs and was passing out, and also leaflets and condoms and lube. They would hang out but that’s stopped. I think that would be really helpful to carry on something like that.’** |

Participants noted that stigma, especially felt stigma, was a barrier to following sexual health recommendations. For some participants, feeling stigmatised due to their LGBTQ+ identity was noted as a driver for substance misuse and sexualised drug use, ultimately leading to risky sex. Stigma in relation to LGBTQ+ relationships inside prisons was outlined as a barrier to following safer sex advice, with some professionals unsupportive when people in prison would seek advice or condoms. This theme was particularly prevalent for bi participants compared to gay men and gay women and amongst TGD compared to cis participants.

Perception of risk also emerged as a key theme. For some, this was driven by optimism bias, with participants outlining that they felt invincible, certainly when they were younger, and others thinking that they would not catch certain illnesses even when having unprotected sex. Participants also noted how their perception of risk would change depending on whether they were under the influence of drugs or alcohol. Several participants noted how the perception of risk amongst (mainly) gay or bi cis men had changed since HIV pre-exposure prophylaxis (PrEP) and HIV post-exposure prophylaxis (PEP) had become more widely available.

Another key theme arising under this domain was the lack of preventative sexual health information available including verbal advice provided by a professional, or via leaflets, or posters, for example. Some participants couldn’t recall ever receiving any preventative sexual health advice from any setting. Other participants reflected how sexual health advice had changed over their lives. Some participants, largely cis women, outlined that they had stopped being opportunistically offered sexual health advice as older women. When sexual health promotion was provided, participants noted it was often hetero or cis normative (although some noted seeing sexual health promotion tailored for cis gay or bi men).

The most prominent theme arising in relation to facilitators for following sexual health advice was access to appropriate sexual health information and advice. The need for access in prisons via multiple formats was emphasised by participants, aiming to normalise conversations about sex in prison. Participants noted that sexual health messaging needed to provide clear and simple safer sex advice, highlighting this was especially important for people with neurodiversity. The need to include a focus on sex between people assigned female at birth was also outlined with participants noting that this is a gap currently. Participants generally felt that the delivery of sexual health information via trusted sources (such as LGBTQ+ organisations) and within community spaces were important facilitators to adhering to advice.

A further theme relating to facilitators of following sexual health advice was the ease of access to preventative measures such as condoms or other contraceptives, ideally via LGBTQ+ spaces and via outreach. Some participants noted that accessing such items was very challenging in prisons.

The final theme arising regarding facilitators of following sexual health advice was the perception of importance of health, with some participants outlining that they viewed their health as a priority and this motivated them following sexual health advice. This theme was slightly more common in people aged 40-59, compared to younger age groups and amongst TGD groups compared to cis groups. People with experience of sex work who were born outside the UK also emphasised this as a driver of following advice.

## Discussion

This research has outlined some of the factors that impact sexual health behaviours and perceptions amongst LGBTQ+ inclusion health groups. Experiences of stigma arose as a key theme, with this highlighted as a barrier to accessing sexual health support, and in following sexual health recommendations. Most commonly, the stigma participants referred to was in relation to their LGBTQ+ identity, rather than their experience of being part of an inclusion health group. LGBTQ+ people experience heterosexism and cisgenderism over the course of their lives and across different sectors and institutions, with the health sector being no exception. These experiences have been highlighted consistently in national research [11].

Some of the barriers to accessing services that are noted from this research are mirrored in a 2023report conducted by Terrence Higgins Trust which highlights a lack of face-to-face appointments, difficulty in booking appointments and limited drop-in services [12]. Whilst access concerns may be felt by the general population, limited access to services is likely to particularly disadvantage inclusion health groups.

Additionally, this research suggests that the perception of risk in LGBTQ+ inclusion health groups was a key barrier to following safer sex advice. This finding is supported by previous evidence considering the perception of risk of STIs and BBVs amongst men who have sex with men [13].

Participants noted the importance of settings offering an inclusive service, more so with regards to LGBTQ+ identities rather than inclusion health groups. The use of language that did not assume a person’s sexual identity or gender identity, the representation of LGBTQ+ communities within services and knowledge about LGBTQ+ issues (such as chemsex) were highlighted as facilitators of accessing services in the future. Finally, participants also noted the value of known and trusted professionals being able to support with sexual health advice or facilitating access to STI testing.

The findings of this study should be considered in light of its strengths and limitations. The recruitment methods utilised a self-selecting sample resulting in selection bias whereby the people who came forwards to take part may not be representative of the wider population. Additionally, although it was initially our intention to utilise peer researchers for all interviews, this was not possible due to the timeframes of the project following achieving ethics approval. Although, in reviewing the interview transcripts, it did not appear that participants being interviewed by the researcher without lived experience were less open regarding their experiences.

Due to the wide range of groups the research was targeting and logistics relating to the research timeframes, nine different researchers were used for the interviews in total. This was to ensure that researchers with relevant lived experience of inclusion health groups, and where possible LGBTQ+ groups, were available to interview participants. This is likely to have increased interviewer bias, although researchers utilised the structured interview schedule developed and received a comprehensive briefing prior to commencing interviews.

The sample was fairly diverse and some exploration of the differing prevalence in themes could be undertaken. However, some groups remained underrepresented, including cis women, younger people and racially minoritised people. As such, some significant experiences may have been missing from the data. For instance, there were very limited findings around the intersect between race and sexual orientation or gender identity. This may reflect the lack of ethnic diversity in the sample but could also relate to the interview methodology and interview schedule.

Further, there was significant overlap in the experience of inclusion health groups, with most participants reporting experience of more than one group. This made it challenging to draw out themes for specific groups unless participants stated that an aspect of their experience was specific to a particular inclusion health group.

It is recommended that commissioners and providers take steps to ensure sexual health provision is delivered in an inclusive way for both LGBTQ+ and inclusion health groups. Further to this, the participation of people with lived experience should increase in policy development, commissioning and delivery of sexual health services and promotion materials. Health systems should harness the power of trusted individuals or organisations for inclusion health and/or LGHBTQ+ groups to opportunistically promote sexual health advice and testing. In prisons specifically, sexual health promotion and preventative items should be easily accessible to encourage safer sexual behaviours. Additionally, there should be improvement of sexual orientation, gender identity and inclusion health group status health monitoring in sexual health and inclusion health settings and these groups should be actively included in research and engagement.

Future research exploring the sexual health experiences of more discrete groups, such as younger LGBTQ+ people or cis women with experience of a particular inclusion health group may be beneficial.

Further work is required to develop interventions that support LGBTQ+ inclusion health groups to access sexual health advice and support. When considering interventions to improve sexual health it is important to recognise that such interventions are likely to be less effective for LGBTQ+ and inclusion health groups if there are barriers to access, as demonstrated in this research. A multi-agency approach is required to further our understanding of the needs and experiences of these groups and to co-design support and services that work for LGBTQ+ inclusion health groups.

## Data Availability

N/A- it was agreed that raw interview data collected would not be accessible outside of the direct research team for the comfort and security of participants.

## Acknowledgments

The authors guarantee that all authors have substantially contributed to this study and article. CE was the chief investigator. DP was the principal investigator and led the data analysis and manuscript preparation. LW led the recruitment and field work. HM provided substantial expert advice on the study design and recruitment. All authors contributed to revisions and accepted the final manuscript.

The authors would like to acknowledge the expertise and support provided by a steering group who oversaw the research project and the participants who generously shared their experiences.

